# Utility of ECG in Screening for Dilated Cardiomyopathy in At-Risk First-Degree Relatives: The DCM Precision Medicine Study

**DOI:** 10.64898/2026.12.15.26370598

**Authors:** Fang Cao, Chelsea Harris, Jinwen Cao, Nicole Howard, Gordon S. Huggins, Garrie Haas, Ekanath Rangan, Sulaiman Somani, Bruna Gomes, Masataka Kawana, Ray E. Hershberger, Matthew T. Wheeler

## Abstract

**BACKGROUND:** The 12-lead electrocardiogram is a standard component of cardiac screening of first-degree relatives (FDRs) of patients with dilated cardiomyopathy (DCM). We present data from paired 12-lead ECGs and adjudicated cardiac imaging from the DCM Precision Medicine Study in FDRs to identify ECG characteristics. The objective is to characterize electrocardiographic findings in FDRs that are associated with imaging findings.

**METHODS:** We analyzed data from the DCM Precision Medicine Study, which included imaging and ECG data from 1,224 probands and 1,778 of their FDRs, obtained from 25 study sites. Associations between ECG and imaging findings in adult FDRs were estimated using generalized estimating equation–type logistic mixed models.

**RESULTS:** A total of 1,332 FDRs met criteria for analysis. The study population was 61.0% women, 30.0% Black, 70.0% White, and 8.8% Hispanic. 7.0% had imaging evidence of DCM and 12.5% had imaging evidence of partial DCM, defined as abnormal imaging with either LV dilation or reduced ejection fraction. FDRs with imaging-confirmed DCM were more likely to have an abnormal or borderline resting ECG than those with no imaging abnormalities (OR 11.8, 95% CI [5.2-26.7]; p<0.001). ECG abnormalities associated with imaging-confirmed DCM in FDRs included left ventricular hypertrophy (OR 2.6 [1.0-6.7]; p=0.04), left atrial enlargement (OR 6.5 [2.2-18.9]; p<0.001), conduction disorders (OR 4.2 [2.2-8.2]; p<0.001), infarct-associated patterns (OR 3.5 [1.5-8.1]; *p*=0.004), and non-specific ST-T wave changes (OR 4.8 [2.8-8.3]; p<0.001). FDRs with a partial DCM phenotype were also more likely than those with normal imaging to have abnormal ECGs (OR 1.8 [1.2-2.9]; p=0.009), including left ventricular hypertrophy (OR 2.2 [1.1-4.7]; p = 0.036) and nonspecific ST-T wave changes (OR 2.37 [1.55-3.62], p<0.001).

**CONCLUSIONS:** Abnormal ECGs in FDRs were associated with DCM-related abnormal imaging findings. These data support recommendations to include 12-lead ECG in the screening of FDRs of patients with dilated cardiomyopathy.

**Central illustration:** 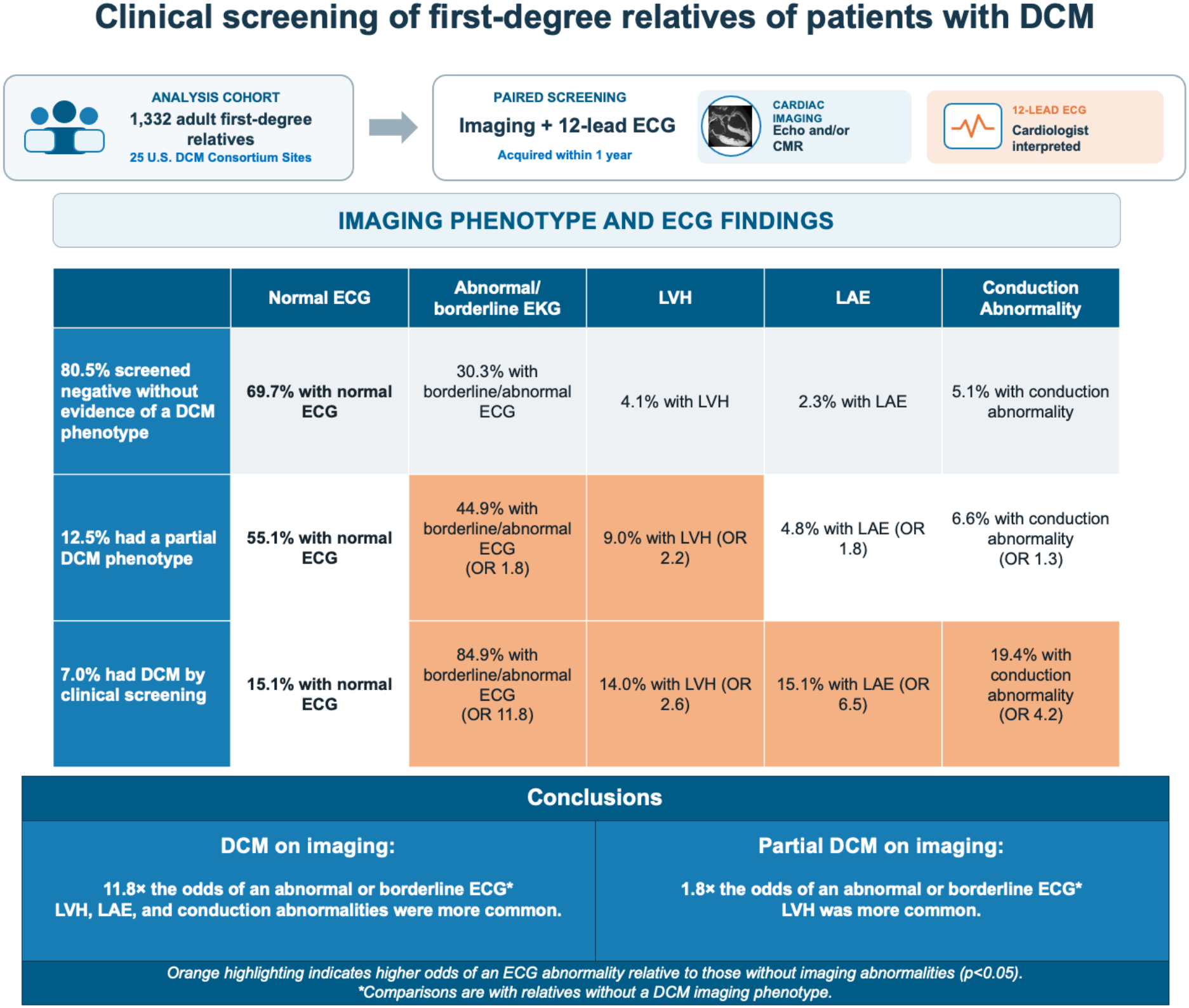

## Introduction

Dilated cardiomyopathy, the most common of the cardiomyopathies, is a leading cause of heart failure^1,2^. Family members of patients with idiopathic dilated cardiomyopathy (DCM) have an approximately 15-30% chance of developing DCM or a partial DCM phenotype, defined as either left ventricular enlargement (LVE) only or left ventricular systolic dysfunction (LVSD) only^3–5^. Current guidelines, including a recent 2025 European Society of Cardiology consensus statement, recommend the use of both ECG and cardiac imaging for clinical screening of first-degree relatives (FDRs) of patients with DCM given their increased risk for developing dilated cardiomyopathy^6–8^. Clinical screening is of particular importance as 1 in 7 FDRs are found to have DCM or a partial DCM phenotype by cardiac imaging, even in the absence of an identifiable pathological variant^5^. Early identification of LVE and LVSD before the development of heart failure symptoms is paramount given their independent association with future development of DCM and the benefit to be derived from initiation of guideline-directed medical therapy^9–12^.

DCM patients are often found to have abnormal ECG findings including left ventricular hypertrophy (LVH), left atrial enlargement (LAE), left bundle branch block (LBBB), atrial fibrillation (AF), and anterolateral T-wave inversions^13,14^. Patients with genetic forms of DCM can also have a higher prevalence of arrhythmia^15,16^. By comparison, our understanding of the prevalence and clinical association of ECG findings in an unselected population of at-risk FDRs, specifically, is limited as most studies on FDRs have focused on the prevalence of DCM phenotypes defined only by cardiac imaging^5,17^. Furthermore, there is limited understanding of the impact of demographic factors (age, race, ethnicity, sex) on ECG findings relevant to DCM in FDRs.

The DCM Precision Medicine Study included the 25 clinical sites of the DCM Consortium^1,3^. Over 1,700 FDRs of DCM patients (probands) were enrolled in the study between 2016 and 2021, with an emphasis on recruiting a diverse study cohort reflective of the general population^3^. The DCM Precision Medicine Study’s general hypothesis was that most DCM has a significant hereditary basis. Probands were enrolled irrespective of any known family history of DCM, allowing the data and conclusions to be more generalizable^5^.

In this analysis of the DCM Precision Medicine Study data, we characterize ECG patterns observed in enrolled first-degree relatives of patients with DCM. Given that DCM is correlated with several common ECG phenotypes including LVH, LAE, conduction abnormality, infarct pattern, and AF^14^, we hypothesized that these same ECG abnormalities would be associated with DCM and partial DCM in FDRs.

## Methods

### DCM Precision Medicine Study

The data for this analysis were collected from the multi-site DCM Precision Medicine Study (NCT03037632), conducted between 2016 and 2021^1,3^. The study aims, design, and data collection process and procedures have been detailed elsewhere^1,3^. In summary, the study enrolled 1,224 patients with DCM (probands) and 1,778 of their FDRs **(Figure 1)**. Study inclusion and exclusion criteria were previously detailed^1,3,5^. The Institutional Review Boards at The Ohio State University and all clinical sites initially approved the study, followed by single Institutional Review Board oversight at the University of Pennsylvania. All participants gave written informed consent. Data from all FDRs aged 18 and older at the time of ECG examination were included; data were excluded from those with other pre-existing cardiovascular disease, incomplete data or unknown status, an interval >1 year between ECG and imaging, and a race other than White or Black due to small numbers, leaving a total of 1,332 FDRs for the analysis **(Figure 1)**. Requests for the participant-level ECG and imaging data used in this analysis may be directed to the DCM Consortium at. The analytic code and study materials are available upon reasonable request.

**Figure 1.**
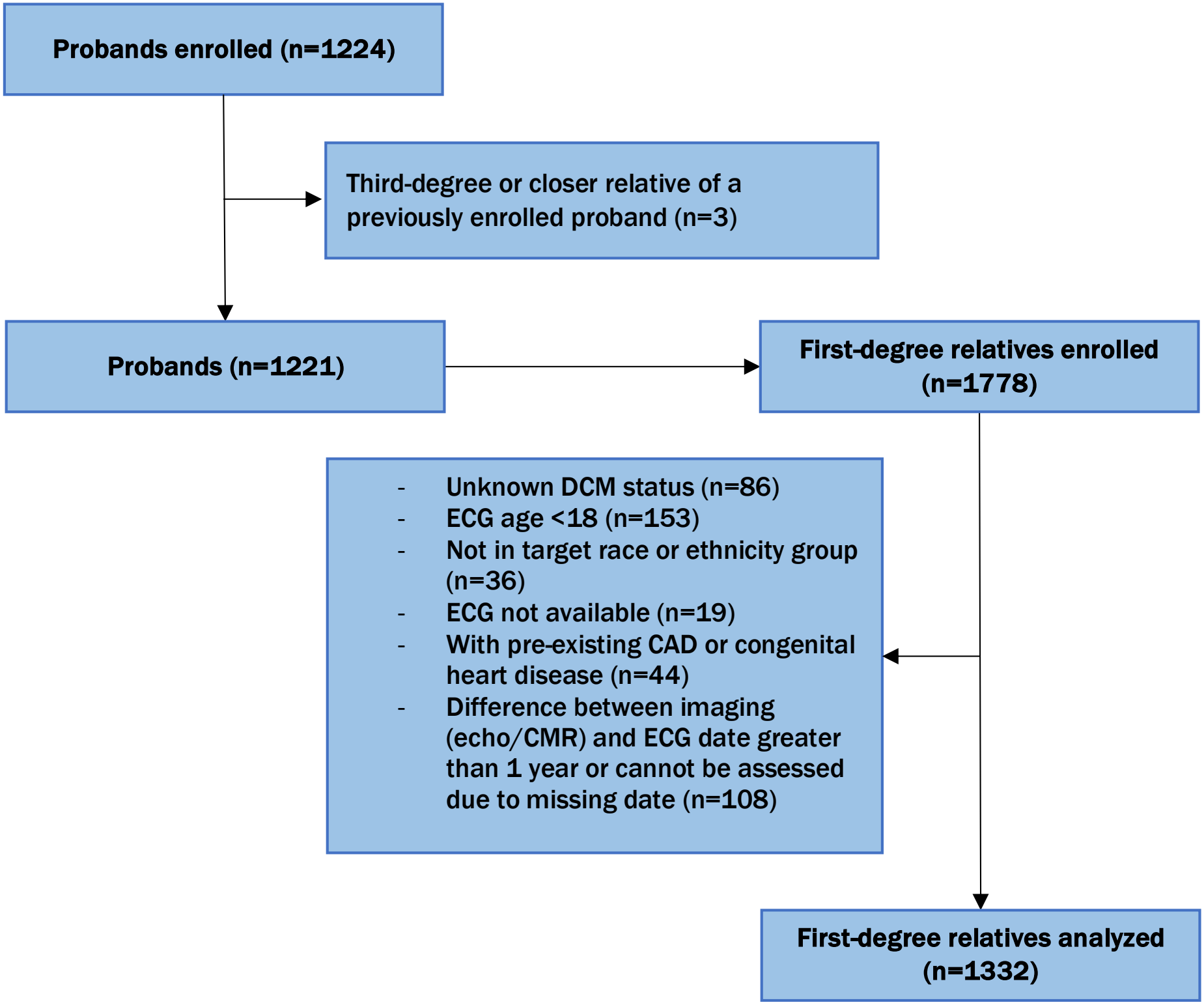
DCM Precision Medicine Study recruitment and analysis

### Cardiovascular Screening for DCM and Partial DCM Phenotypes

The diagnostic criteria for probands and their FDRs have been described previously^1,3,5^. Briefly, all probands met diagnostic criteria for DCM, specifically LVSD, defined by left ventricular ejection fraction <50%, as well as LVE, defined by a left ventricular internal diastolic dimension ≥95^th^ percentile for their age and sex, with other usual clinical causes of DCM excluded^1,3,5^. Existing echocardiography and CMR data were then utilized to retrospectively validate the study’s DCM phenotype^5^.

At enrollment, probands were asked to contact all living FDRs and to seek their oral permission for contact by study personnel for study enrollment^5^. For FDRs without prior clinical cardiovascular screening, a research-based cardiovascular-directed history and examination, a 12-lead surface electrocardiogram, and a transthoracic echocardiogram were obtained in most cases at a DCM Consortium site. Alternatively, the results of clinical screening accomplished by the family member’s physician, as part of recommended clinical care, were used. ECG interpretation was performed by the Ohio State University site principal investigator (G.H.). Research echocardiograms were interpreted at research sites by study site personnel. Clinical data from FDRs were centrally adjudicated to establish whether DCM, LVSD, or LVE phenotypes were present^5^. All clinical data were adjudicated by reviewers blinded to knowledge of family relationships or genetic information. First-degree relatives who had either LVSD or LVE without known cause were referred to as having a partial DCM phenotype.

### Demographic and Clinical information

Participant demographics (age at ECG, sex, race, and ethnicity) and health history were collected through structured interviews and medical record questionnaires^5^. Self-reported race and ethnicity data were also included in this study because of their relevance for health outcomes^18^. Participants self-reported race and ethnicity using structured race categories (Native American or Alaska Native, Asian, Black, Native Hawaiian or Pacific Islander, White, >1 race, or unknown) and Hispanic ethnicity (yes, no, or unknown).

### Statistical Analysis

Characteristics of FDRs were described by DCM class (DCM, defined by LVE and LVSD; partial DCM, defined by LVE or LVSD only; or none). ECG characteristics were described by demographic subgroups. The age at ECG was categorized into quartiles because age was not linearly associated with outcomes.

Common ECG phenotypes were investigated in this analysis, including chamber hypertrophy (LAE, LVH), conduction abnormalities (including RBBB, LBBB, IVCD, and 1^st^-degree AV block), nonspecific ST-T wave changes, and myocardial infarction. The consistency between ECG findings and imaging-based DCM diagnosis was evaluated by sensitivity, specificity, positive predictive values, and negative predictive values. Model-based estimates of these quantities at a typical US advanced heart failure program were obtained using moments-based^19^ or generalized estimating-equation (GEE)-type^20^ logistic mixed models estimated with residual subject-specific pseudo-likelihood. The models included a random effect for proband enrollment site to account for site heterogeneity; inferences are thus conditional on site. Intra-familial correlation was accounted for within a GEE framework by using a working independence correlation matrix and the Morel, Bokossa, and Neerchal (MBN) bias-corrected empirical covariance estimator^21^. The associations between DCM class and the presence or absence of each ECG finding were examined using the same approach additionally including fixed effects for age at ECG (quartile), sex, race (Black or White), and ethnicity (Hispanic or not). Odds ratios and 95% confidence intervals (CIs) were produced using the standard normal distribution by exponentiating coefficients. All statistical tests were two-sided with a significance level of 0.05. All analyses were performed in R version 4.2.2 (R Foundation) and SAS/STAT 15.2 software, Version 9.4 (TS1M7) of the SAS System for 64-bit Linux (SAS Institute).

### Independent Data Access and Analysis

Dr. Ray E. Hershberger had full access to all data used in this study and takes responsibility for the integrity of the data and the accuracy of the analysis.

## Results

### Demographic and clinical characteristics of the study FDRs

Among the 1,332 FDRs who met study inclusion criteria, the mean age was 44.5 years. Overall, 61.0% were female, with 30.0% identifying themselves as Black, 70.0% as White (including Hispanic), and 8.8% as Hispanic **(Table 1).** Cardiovascular risk factors for DCM were common in the FDR study cohort: 26.1% had hypertension, 7.1% had diabetes, 44.4% were obese, and 12.8% had high cholesterol. Of included FDRs, 7.0% exhibited evidence of DCM and 12.5% exhibited LVE-alone or LVSD-alone. The remaining 80.5% did not exhibit LVE or LVSD on imaging at study assessment. FDRs with DCM were more likely to be older, to be Black, and to have hypertension and diabetes compared to FDRs with partial DCM or without abnormal DCM findings.

**Table 1:** Demographic and Clinical Characteristics of First-Degree Relatives of Patients with Dilated Cardiomyopathy by DCM Status.

| **Characteristic** | Total (N=1332) |  | DCM (N=93) |  | Partial DCM (N= 167) |  | No LVE or LVSD (N=1072) |  |
|  | N | % | N | % | N | % | N | % |
|---|---|---|---|---|---|---|---|---|
| **Sex** |  |  |  |  |  |  |  |  |
| Male | 519 | 39.0% | 39 | 41.9% | 60 | 35.9% | 420 | 39.2% |
| Female | 813 | 61.0% | 54 | 58.1% | 107 | 64.1% | 652 | 60.8% |
| **Race** |  |  |  |  |  |  |  |  |
| Black | 399 | 30.0% | 41 | 44.1% | 49 | 29.3% | 309 | 28.8% |
| White | 933 | 70.0% | 52 | 55.9% | 118 | 70.7% | 763 | 71.2% |
| **Hispanic Status** |  |  |  |  |  |  |  |  |
| Hispanic | 117 | 8.8% | 9 | 9.7% | 10 | 6.0% | 98 | 9.1% |
| Non-Hispanic | 1,215 | 91.2% | 84 | 90.3% | 157 | 94.0% | 974 | 90.9% |
| **FDRs’ Age Quartile, years** |  |  |  |  |  |  |  |  |
| 1<br>[18.0-29.7] | 333 | 25.0% | 16 | 17.2% | 32 | 19.2% | 285 | 26.6% |
| 2<br>[29.7-43.1 ] | 333 | 25.0% | 14 | 15.1% | 43 | 25.7% | 276 | 25.7% |
| 3<br>[43.3-57.9] | 333 | 25.0% | 33 | 35.5% | 45 | 26.9% | 255 | 23.8% |
| 4<br>[58.1-94.2] | 333 | 25.0% | 30 | 32.3% | 47 | 28.1% | 256 | 23.9% |
| **Hypertension** |  |  |  |  |  |  |  |  |
| Yes | 347 | 26.1% | 44 | 47.3% | 60 | 35.9% | 243 | 22.7% |
| No | 985 | 73.9% | 49 | 52.7% | 107 | 64.1% | 829 | 77.3% |
| **Diabetes** |  |  |  |  |  |  |  |  |
| Yes | 94 | 7.1% | 19 | 20.4% | 15 | 9.0% | 60 | 5.6% |
| No | 1,238 | 92.9% | 74 | 79.6% | 152 | 91.0% | 1,012 | 94.4% |
| **Obesity** |  |  |  |  |  |  |  |  |
| Yes | 589 | 44.4% | 47 | 51.1% | 97 | 58.1% | 445 | 41.6% |
| No | 739 | 55.6% | 45 | 48.9% | 70 | 41.9% | 624 | 58.4% |
| *Missing* | 4 |  | 1 |  | 0 |  | 3 |  |
| **High Cholesterol** |  |  |  |  |  |  |  |  |
| Yes | 170 | 12.8% | 35 | 37.6% | 31 | 18.6% | 104 | 9.7% |
| No | 1,162 | 87.2% | 58 | 62.4% | 136 | 81.4% | 968 | 90.3% |
| **Pulmonary Disease** |  |  |  |  |  |  |  |  |
| Yes | 13 | 1.0% | 1 | 1.1% | 5 | 3.0% | 7 | 0.7% |
| No | 1,319 | 99.0% | 92 | 98.9% | 162 | 97.0% | 1,065 | 99.3% |

### ECG abnormalities in FDRs with imaging evidence of DCM or partial DCM

The most common ECG abnormalities found in FDRs included LVH (5.4%), LAE (3.5%), non-specific ST-T wave changes (11.4%), and sinus bradycardia (21.0%) **(Table 2, Supplemental Table 1).** The ECG abnormalities that showed a higher prevalence in FDRs with partial DCM and an even higher prevalence in FDRs with DCM were LVH, LAE, an aggregate of conduction disorders, and AF (**Table 2, Supplemental Table 1**). For FDRs with DCM, the most common ECG abnormalities included LVH (14.0%), LAE (15.1%), non-specific ST-T wave changes (34.4%), conduction disease (19.4%), and IVCD (11.8%).

**Table 2:** ECG Characteristics of First-Degree Relatives of Patients with Dilated Cardiomyopathy by DCM Status.

| **Characteristic** | Total (N=1332) |  | DCM (N=93) |  | Partial DCM (N=167) |  | No LVE or LVSD (N=1072) |  |
|  | N | % | N | % | N | % | N | % |
|---|---|---|---|---|---|---|---|---|
| **ECG Findings** |  |  |  |  |  |  |  |  |
| Abnormal/Borderline | 478 | 35.9% | 79 | 84.9% | 75 | 44.9% | 324 | 30.3% |
| Abnormal | 311 | 23.4% | 74 | 79.6% | 51 | 30.5% | 186 | 17.4% |
| Borderline | 167 | 12.6% | 5 | 5.4% | 24 | 14.4% | 138 | 12.9% |
| Normal | 852 | 64.1% | 14 | 15.1% | 92 | 55.1% | 746 | 69.7% |
| *Missing* | 2 |  | 0 |  | 0 |  | 2 |  |
| **LVH** |  |  |  |  |  |  |  |  |
| Yes | 72 | 5.4% | 13 | 14.0% | 15 | 9.0% | 44 | 4.1% |
| No | 1,260 | 94.6% | 80 | 86.0% | 152 | 91.0% | 1,028 | 95.9% |
| **LAE** |  |  |  |  |  |  |  |  |
| Yes | 47 | 3.5% | 14 | 15.1% | 8 | 4.8% | 25 | 2.3% |
| No | 1,285 | 96.5% | 79 | 84.9% | 159 | 95.2% | 1,047 | 97.7% |
| **Conduction abnormality (Aggregate)** |  |  |  |  |  |  |  |  |
| Yes | 84 | 6.3% | 18 | 19.4% | 11 | 6.6% | 55 | 5.1% |
| No | 1,248 | 93.7% | 75 | 80.6% | 156 | 93.4% | 1,017 | 94.9% |
| **MI abnormality (Aggregate)** |  |  |  |  |  |  |  |  |
| Yes | 43 | 3.2% | 10 | 10.8% | 2 | 1.2% | 31 | 2.9% |
| No | 1,289 | 96.8% | 83 | 89.2% | 165 | 98.8% | 1,041 | 97.1% |
| **Atrial Fibrillation** |  |  |  |  |  |  |  |  |
| Yes | 11 | 0.8% | 4 | 4.3% | 4 | 2.4% | 3 | 0.3% |
| No | 1,321 | 99.2% | 89 | 95.7% | 163 | 97.6% | 1,069 | 99.7% |

Based on models fit to data presented in Table 2 and Supplemental Table 1, ECGs that had any underlying abnormalities (including LVH, LAE, ST-T wave changes, etc.) or were considered borderline have an estimated sensitivity of 0.59 (95% CI, 0.52 – 0.66), specificity of 0.70 (95% CI, 0.67 – 0.73), positive predictive value of 0.32 (95% CI, 0.27 – 0.37), and negative predictive value of 0.87 (95% CI, 0.85 – 0.90) as a measure for imaging-confirmed DCM/partial DCM among first-degree relatives of DCM patients seen at a typical US heart failure program. In other words, with this negative predictive value, 1 in 8 FDRs with a normal ECG (106/852) still had LVE and/or LVSD.

After controlling for demographic characteristics, abnormal or borderline ECGs were 11.8 times more likely to be identified in FDRs with DCM (OR, 11.8 [95% CI, 5.22-26.7]; *p* <0.001) and 1.8 times more likely to be identified in FDRs with a partial DCM phenotype (OR, 1.8 [95% CI, 1.2-2.9]; p=0.009), compared to those with normal imaging findings **(Figure 2)**. Abnormal or borderline ECGs were more likely to be found in male than in female FDRs, occurring in 38.8% of male FDRs and 34.1% of female FDRs (OR, 1.4 [95% CI, 1.0-1.8]; p=0.04). ECG abnormalities were also more likely to be identified in Black FDRs compared to White FDRs (OR, 1.6, [95% CI, 1.2-2.1], *p* = 0.004). There was no significant difference in the rate of ECG abnormalities between Hispanic and non-Hispanic FDRs (OR, 1.28 [95% CI, 0.75-2.17]; *p* = 0.37). Oldest quartile FDRs (age 58-94) were more likely to have ECG abnormalities than the youngest FDRs (age 18-30) (OR, 4.5 [95% CI, 3.2-6.3]; *p*<0.001). As an additional analysis, we further analyzed the partial DCM phenotype separately as LVSD only or LVE only and observed no significant differences in demographic patterns.

**Figure 2:**
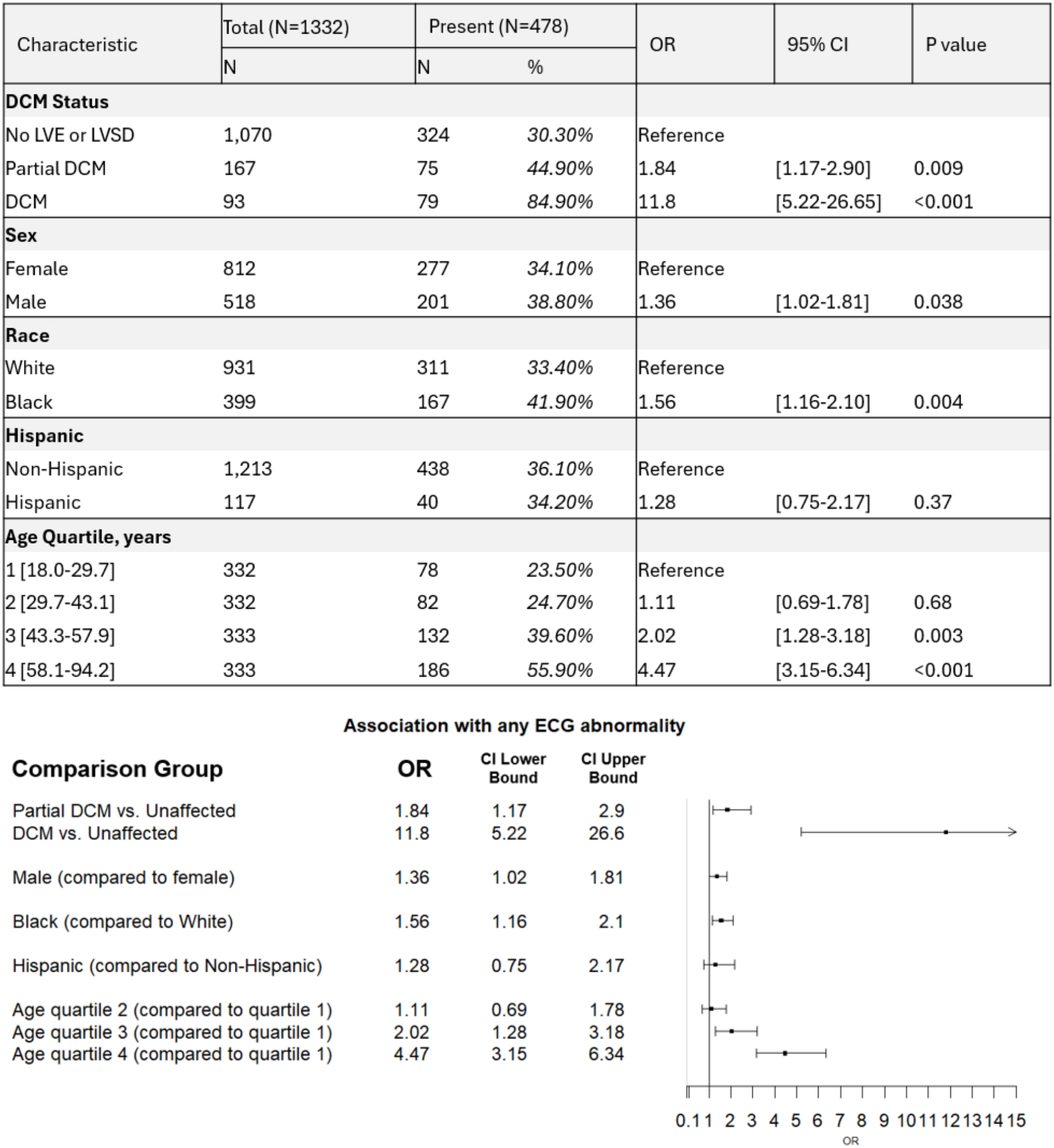
Association of DCM Status with abnormal or borderline ECG findings among first-degree relatives of patients with dilated cardiomyopathy. *P value was based on a generalized estimating-equation (GEE)-type logistic mixed model with residual subject-specific pseudo-likelihood. The models included a random effect for proband enrollment site to account for site heterogeneity; inferences are thus conditional on site. Intra-familial correlation was accounted for within a GEE framework by using a working independence correlation matrix and the Morel, Bokossa, and Neerchal (MBN) bias-corrected empirical covariance estimator. Odds ratios for each characteristic are adjusted for all other characteristics included in the figure. 2 observations were removed from the model due to missing ECG findings. ECG refers to electrocardiogram

### Specific ECG phenotypes and their associations with imaging-confirmed DCM and partial DCM phenotypes

Specific ECG phenotypes were found more frequently in FDRs with imaging findings of DCM. After adjusting for sex, race, Hispanic ethnicity, and age at ECG, LVH was found to be associated with DCM about 2.6-fold compared to FDRs with normal imaging findings (OR, 2.6 [95% CI, 1.02-6.73]; p=0.045) (**Figure 3**). LVH was also associated with a partial DCM phenotype (OR, 2.2 [95% CI, 1.05-4.68]; p=0.036) (**Figure 3**). LAE was 6.5-fold as likely to be found in FDRs with DCM (OR, 6.5 [95% CI, 2.2-18.9]; p<0.001) compared to those with normal imaging findings **(Supplemental Figure 1).** FDRs with DCM were also more likely to have at least one conduction abnormality (19.4% versus 5.1%; OR, 4.2 [95% CI, 2.2-8.2]; p<0.001) (**Supplemental Figure 2**). Specifically, LBBB (4.3% vs 0.3%) and nonspecific IVCD (11.8% vs 0.5%) were strongly enriched in DCM, while RBBB (0% vs 2.0%) and first-degree AV block (5.4% vs 2.5%, NS) were not. Other changes associated with FDRs with DCM include at least one infarct-associated ECG change (10.8% versus 2.9%; OR, 3.5 [95% CI, 1.5-8.1]; p=0.004) **(Supplemental Table 2)** and non-specific ST-T wave changes (34.4% versus 8.4%; OR, 4.8 [95% CI, 2.8-8.3]; p<0.001) **(Supplemental Table 3)**.

**Figure 3:**
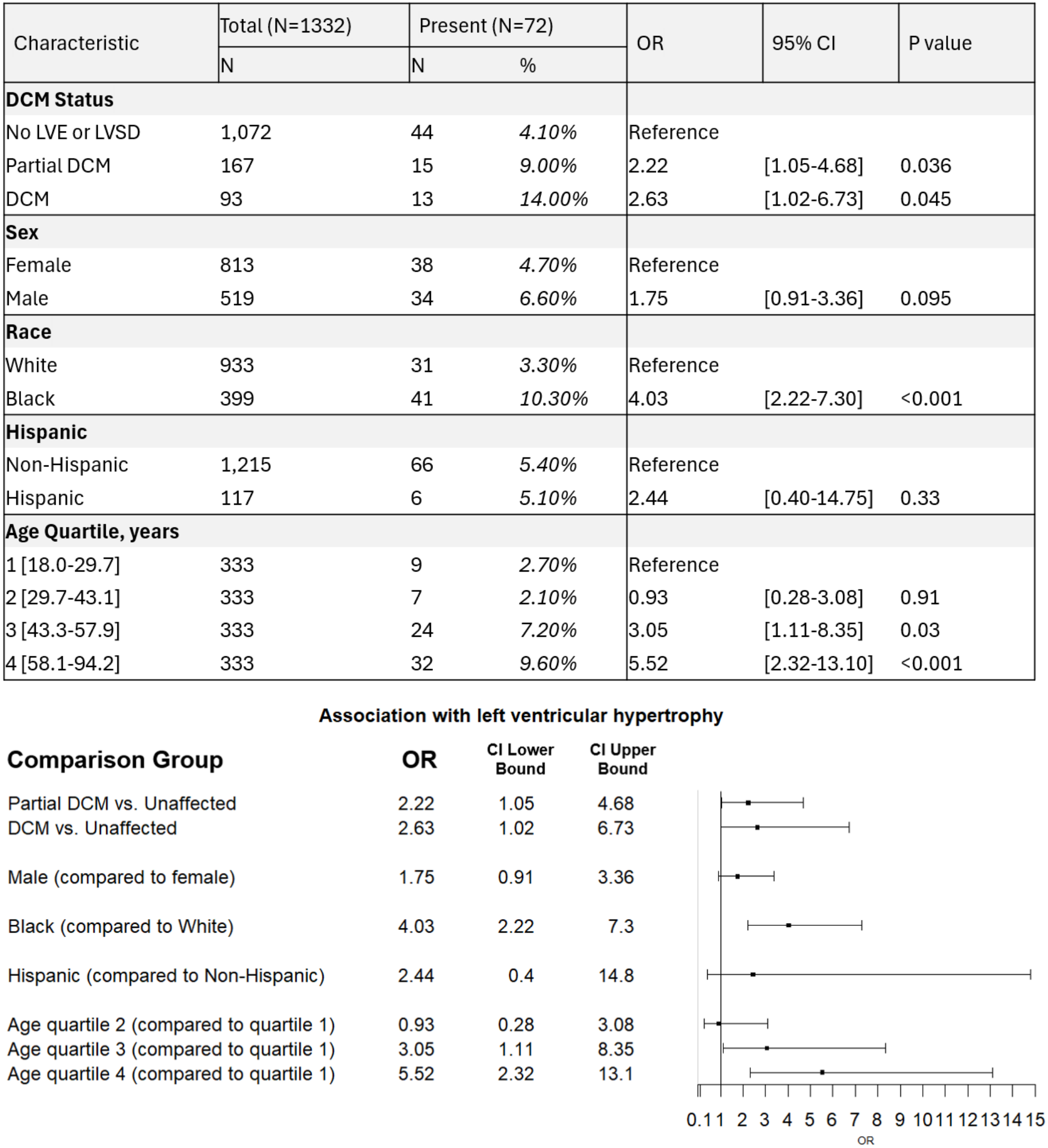
Association of DCM status with presence of ECG left ventricular hypertrophy among first-degree relatives of patients with dilated cardiomyopathy. *P value was based on a generalized estimating-equation (GEE)-type logistic mixed model fit with residual subject-specific pseudo-likelihood. The models included a random effect for proband enrollment site to account for site heterogeneity; inferences are thus conditional on site. Intra-familial correlation was accounted for within a GEE framework by using a working independence correlation matrix and the Morel, Bokossa, and Neerchal (MBN) bias-corrected empirical covariance estimator. Odds ratios for each characteristic are adjusted for all other characteristics included in the figure.

Additional ECG phenotypes such as 1^st^-degree AV block **(Supplemental Table 4)** were present at lower rates in the target population. Analysis of additional ECG phenotypes suggested that these phenotypes were too infrequent in the current study to identify clinically significant findings.

## Discussion

The 12-lead electrocardiogram has been and continues to be recommended in the screening of first-degree relatives for DCM given ease of testing, low cost, and widespread availability. Nonetheless, there is limited understanding of expected ECG findings and clinical implications relevant to DCM. We define the prevalence of ECG patterns described in patients at risk for DCM^14^ in a large-scale analysis of cardiologist-interpreted ECGs obtained from over 1,300 first-degree relatives at 25 medical centers across the US, thereby providing data more broadly representative of FDRs seen in US advanced HF programs than prior single-country cohorts. The findings presented build upon prior ECG studies of relatives of DCM patients that enrolled smaller, less diverse populations outside the US, including 563 relatives from 211 families in Denmark (Vissing et al.) and 779 genotype-positive relatives from 300 families in Spain (Cabrera-Romero et al.)^22,23^, or investigated only first-degree relatives of DCM patients with mutations in a single gene^24^.

After controlling for the higher odds of ECG abnormalities in self-identified Black, male, and older individuals, the odds of finding an abnormal/borderline ECG were 11.8-fold higher in FDRs with imaging-defined DCM and 1.8-fold higher in FDRs with partial DCM when compared to those with normal imaging. Over 84% of FDRs in our population with imaging criteria for dilated cardiomyopathy had an abnormal/borderline ECG, higher than the 55% identified in a prior study^22^, possibly due to more inclusive ECG abnormality criteria. Our analysis demonstrating the significance of abnormal ECGs in identifying underlying DCM is consistent with prior studies, including findings that an abnormal ECG independently predicted DCM in genotype-positive relatives^23^ and more recent findings that ECG abnormalities in FDRs were significantly associated with future development of DCM^23^.

Left atrial enlargement, left ventricular hypertrophy, conduction abnormalities, MI-associated ECG patterns, and non-specific ST-T wave changes were prevalent in our cohort of FDRs and significantly associated with greater odds of having DCM-related imaging findings. LVH and LAE were found to be significantly associated with underlying structural disease as identified on imaging. Equally important is the finding that a normal 12-lead ECG was found in FDRs with DCM (15%) as well as FDRs with only LVE/LVSD (55%). Approximately 1 in 8 FDRs with a normal ECG still had LV enlargement or increased LV systolic diameter, suggesting benefit to additional imaging. These data confirm that imaging should continue to be included in the screening of first-degree relatives.

DCM is well-established to be associated with higher risk of arrhythmia/conduction disorders, including atrial fibrillation, AV block, LBBB, and RBBB, and we hypothesized these phenotypes would be significantly correlated with DCM^14–16,24^. Taken together, LBBB, RBBB, 1^st^-degree AV block, and non-specific IVCD were associated with 4-fold higher odds of evidence of DCM on imaging. Recently, a study of 292 FDRs of probands with genotype-elusive DCM found that a prolonged baseline QRS duration >120 ms on EKG was associated with subsequent DCM or isolated LVSD (HR 7.24, 95% CI 2.25– 23.3)^25^. Individually, conduction disorders besides nonspecific IVCD each had a low prevalence in our cohort of FDRs, possibly because we analyzed a single resting ECG or due to the FDRs being in the initial stages of their cardiomyopathy, given the difference in study design. Finally, we identified that infarct patterns on ECG, many of which were observed in patients with no prior history of MI, were associated with DCM, correlating with the literature, which confirms Q-waves as a significant finding in DCM patients^14^.

Abnormal ECGs were observed at significantly higher rates in Black FDRs compared to White FDRs, including higher rates of non-specific ST-T-wave changes and LVH. Given that Black individuals have 2-fold to 3-fold higher rates of DCM incidence compared to White individuals^26^, these findings support that Black patients may have higher risk of cardiac abnormalities. The existing literature has similarly identified increased rates of LVH in hypertensive patients who are Black^27^, and in the general population, after controlling for socio-economic and anatomical factors through ECG^28^, echocardiography^27^ and cardiac MR imaging^29^. However, whether higher rates of LVH correlate with higher lifetime rates of cardiomyopathy remain unknown. Overall, findings from this analysis demonstrated that the significant ECG phenotypes identified can be broadly applied to patients.

FDRs evaluated in the study included individuals across the adult age spectrum. As the risk of development of overt DCM is age-dependent, many FDRs who are found on screening not to have imaging evidence of DCM phenotypes at the time of study may develop DCM in the future. Importantly, 30% of FDRs in this study with neither LVE nor LVSD have abnormal or borderline findings on ECG. The long-term clinical consequence of abnormal/borderline ECG findings in FDRs with normal imaging requires further study. An artificial intelligence–enhanced ECG model stratified the risk of incident DCM in two familial cohorts, with 5-year negative predictive values of over 90%^30^. These novel techniques can further enhance the role of ECG in guiding imaging surveillance.

## Limitations

While this analysis is based on data obtained from a large and diverse DCM screening study with multi-center involvement, there remain several limitations. First, only one ECG was obtained at enrollment, so this cross-sectional study design was not able to investigate ECG changes over disease progression. As expected, very few arrhythmias were detected, although DCM is known to be associated with higher rates of atrial fibrillation and ventricular arrhythmias^14,31^. Such events could have been identified by long-term ambulatory rhythm monitors or wearable devices, which were not implemented in this study. Second, only one reader interpreted the ECGs, which raises concerns about reproducibility. Third, DCM probands in this study were recruited from advanced heart failure centers of tertiary and quaternary medical centers, which may represent a sicker baseline patient cohort as compared to patients in community centers^5^. Whether this affects the illness frequency and severity of FDRs remains unknown, so caution is likely needed when applying these conclusions more broadly. Fourth, the time between ECG and imaging was up to a year, allowing time for interval disease development. Fifth, only about one-third of living FDRs of recruited probands participated in this study, so some FDRs may be more health-focused and engaged with the medical system, and the actual rates of ECG abnormality in all FDRs may be different than currently estimated. However, this limitation should not have a major effect on the assessment of correlation between abnormal ECG and imaging findings.

## Conclusions

Overall, this analysis, which benefits from increased representation of individuals from Black and Hispanic communities, women, and adults across the lifespan^3,5^, presents a comprehensive overview of the key ECG phenotypes among FDRs of DCM probands. It demonstrates both the clinical utility of ECG and the importance of additional workup for FDRs with any abnormal ECG findings, such as with downstream imaging or ambulatory rhythm monitoring devices. Combined with current guidelines for imaging workup of all FDRs, ECGs contribute benefit in predicting underlying pathology in FDRs who are genetically at risk for DCM.

## Data Availability

Independent Data Access and Analysis: Requests for the participant-level ECG and imaging data used in this analysis may be directed to the DCM Consortium. The analytic code and study materials are available upon reasonable request. Independent Data Access and Analysis: Dr. Hersberger had full access to all data used in this study and takes responsibility for the integrity of the data and the accuracy of the analysis.

## Acknowledgements

The investigators thank the families with DCM who have participated in this study, without whom this effort would not be possible.

## Supplemental Material

- **Supplemental Figure 1.** Association of DCM status with presence of ECG left atrial enlargement among first-degree relatives of patients with dilated cardiomyopathy
- **Supplemental Figure 2.** Association of DCM status with presence of ECG conduction disorders among first-degree relatives of patients with dilated cardiomyopathy (LBBB, RBBB, IVCD, and first-degree AV block)
- **Supplemental Table 1.** All tested ECG phenotypes for first-degree relatives of patients with dilated cardiomyopathy
- **Supplemental Table 2.** Percentages with infarct-associated ECG changes among first-degree relatives of patients with dilated cardiomyopathy
- **Supplemental Table 3.** Percentages with nonspecific ST-T wave changes among first-degree relatives of patients with dilated cardiomyopathy
- **Supplemental Table 4.** Percentages with first-degree atrioventricular block among first-degree relatives of patients with dilated cardiomyopathy

## ABBREVIATIONS

AV block: atrioventricular block
AF: atrial fibrillation
CAD: coronary artery disease
CI: confidence interval
CMR: cardiac magnetic resonance
DCM: dilated cardiomyopathy
ECG: electrocardiogram
FDR: first-degree relative
HR: hazard ratio
IVCD: intraventricular conduction delay
LAE: left atrial enlargement
LBBB: left bundle branch block
LVE: left ventricular enlargement
LVEF: left ventricular ejection fraction
LVH: left ventricular hypertrophy
LVIDD: left ventricular internal diastolic dimension
LVSD: left ventricular systolic dysfunction
MI: myocardial infarction
OR: odds ratio
RBBB: right bundle branch block

